# Quantitative assessment of bone marrow fibrosis reveals prognostic disease evolution in myeloproliferative neoplasms

**DOI:** 10.64898/2026.12.08.26369914

**Authors:** Ruoyu Wang, Len Brandes, Thomas Fletcher, Anna Kotanska, Vasco Ferreira Pinto, Jens Rittscher, Alan Aberdeen, Hosuk Ryou, Mingyi Chen, Gerald Höfler, David M. Ross, Adam J. Mead, Jyoti Nangalia, Bridget S. Wilkins, Elizabeth Joanna Baxter, Anna L. Godfrey, Claire N. Harrison, Korsuk Sirinukunwattana, Daniel Royston

## Abstract

Bone marrow fibrosis is central to the assessment of myeloproliferative neoplasms (MPNs), but conventional four-tier MF grading may obscure clinically relevant disease evolution. We tested whether continuous quantitative fibrosis assessment using Continuous Indexing of Fibrosis (CIF) captures prognostic and longitudinal information beyond conventional grading. The previously validated CIF Mean>P70, representing mean fibrosis within the highest-scoring 30% of analysable biopsy regions, was evaluated in 866 patients with MPN (234 deaths; median observation, 5.4 years), including 267 with sequential biopsies. Baseline CIF was strongly associated with overall survival (HR 1.27 per 0.1-unit increase, 95% CI 1.21– 1.33; p<0.001) and retained prognostic significance after adjustment for age, sex and MF grade (HR 1.18, 95% CI 1.04–1.32; p<0.01). Repeat CIF assessment provided additional prognostic information beyond baseline measurement and remained associated with survival even when conventional MF grade was unchanged across all available biopsies (adjusted HR 1.51, 95% CI 1.13–2.01; p<0.01). Reductions in CIF across quantitative MF-related thresholds identified patients with better subsequent survival, whereas corresponding MF-grade transitions did not distinguish outcome. In longitudinal samples from the PT1 randomised comparison of anagrelide versus hydroxycarbamide in high-risk ET, CIF quantitatively reproduced the previously reported treatment-associated divergence in fibrosis and resolved significantly different longitudinal trajectories between treatment arms on a continuous scale. Together, these findings demonstrate that clinically and prognostically relevant MPN fibrosis evolution occurs within conventional MF grades and can be resolved by continuous quantitative assessment. By combining prognostic information with quantitative measurement of treatment-associated change, CIF provides a framework for longitudinal assessment of disease modification in MPN therapeutic trials.

## INTRODUCTION

The evaluation of fibrosis severity is an important component of bone marrow trephine (BMT) assessment in the myeloproliferative neoplasms (MPN) and is embedded in current World Health Organisation (WHO) and International Consensus Classification (ICC) schemes [^1,2^]. It is also a component of the International Working Group-Myeloproliferative Neoplasms Research and Treatment (IWG-MRT) response criteria of MPNs [^3–5^]. The most widely employed fibrosis grading scheme, based on European consensus criteria, comprises four categories (MF-0-3) and by convention requires manual evaluation of reticulin-stained tissue sections [^6^]. However, manual MF assessment lacks precision and does not comprehensively accommodate fibrotic heterogeneity.

In previous work we developed an AI-based approach (Continuous Indexing of Fibrosis [CIF]) that improves the detection and quantitation of marrow fibrosis in MPN using routine diagnostic BMT samples [^7^]. CIF was also seen to reveal important subjectivity in fibrosis assessment, with the detection of treatment-induced changes beyond the sensitivity of conventional assessment in the context of a clinical trial of myelofibrosis [^8^]. A subsequent large-scale evaluation study demonstrated that CIF-assisted interpretation significantly improves agreement among expert haematopathologists and supports more reproducible and efficient fibrosis assessment in routine diagnostic practice [^9^].

Notwithstanding the potential of CIF to improve routine diagnostic practice and refine clinical trial evaluation in MPN, a critical question is whether the additional quantitative information it provides is clinically meaningful at the level of patient outcome. In particular, it is important to determine whether continuous fibrosis measurement can detect longitudinal changes in marrow fibrosis that are not captured by conventional categorical grading and thereby provide a more sensitive measure of treatment-associated change. Here, we assessed the prognostic value of CIF in a large and diverse multi-centre MPN cohort and examined whether longitudinal quantitative assessment of fibrosis provides information beyond baseline evaluation and conventional MF grade. We specifically tested whether longitudinal variation in CIF remains prognostically informative when conventional WHO fibrosis grade is unchanged, and whether reductions across quantitative MF-related thresholds identify differences in subsequent survival not captured by corresponding changes in categorical MF grade. The inclusion of longitudinal samples from the Primary Thrombocythemia-1 (PT1) randomised comparison of anagrelide versus hydroxycarbamide in high-risk ET provided an opportunity to evaluate CIF in randomised clinical-trial material. PT1 demonstrated important differences in vascular outcomes and fibrotic transformation between treatment arms [^10^], with subsequent histological analysis establishing greater longitudinal reticulin accumulation with anagrelide [^11^]. We therefore tested whether CIF could quantitatively resolve this established treatment-associated divergence in marrow fibrosis beyond conventional MF grading.

## METHODS

### Fibrosis quantitation by CIF

CIF is a deep-learning model applied to reticulin-stained BMT whole-slide images (WSI), as previously described [^7^]. Briefly, each WSI is divided into 512 × 512-pixel tiles at 0.264 µm per pixel. Background regions are excluded, along with scanning and staining artefacts. Tiles containing more than 80% non-haematopoietic tissue, including bone, haemorrhage or adipose tissue, are also excluded. Each analysable tile is assigned a continuous fibrosis score from 0 to 1, which can be visualised as a heatmap over the WSI (Figure 1A). For this study, we used the slide-level metric CIF Mean>P70, the mean fibrosis score of the 30% highest-scoring tiles on each slide, as defined in our clinical evaluation study [^9^] (Figure 1B). Unless otherwise specified, CIF refers to CIF Mean>P70 throughout this study. We used CIF version 2.1.2, released on 15 April 2026.

**Figure 1.**
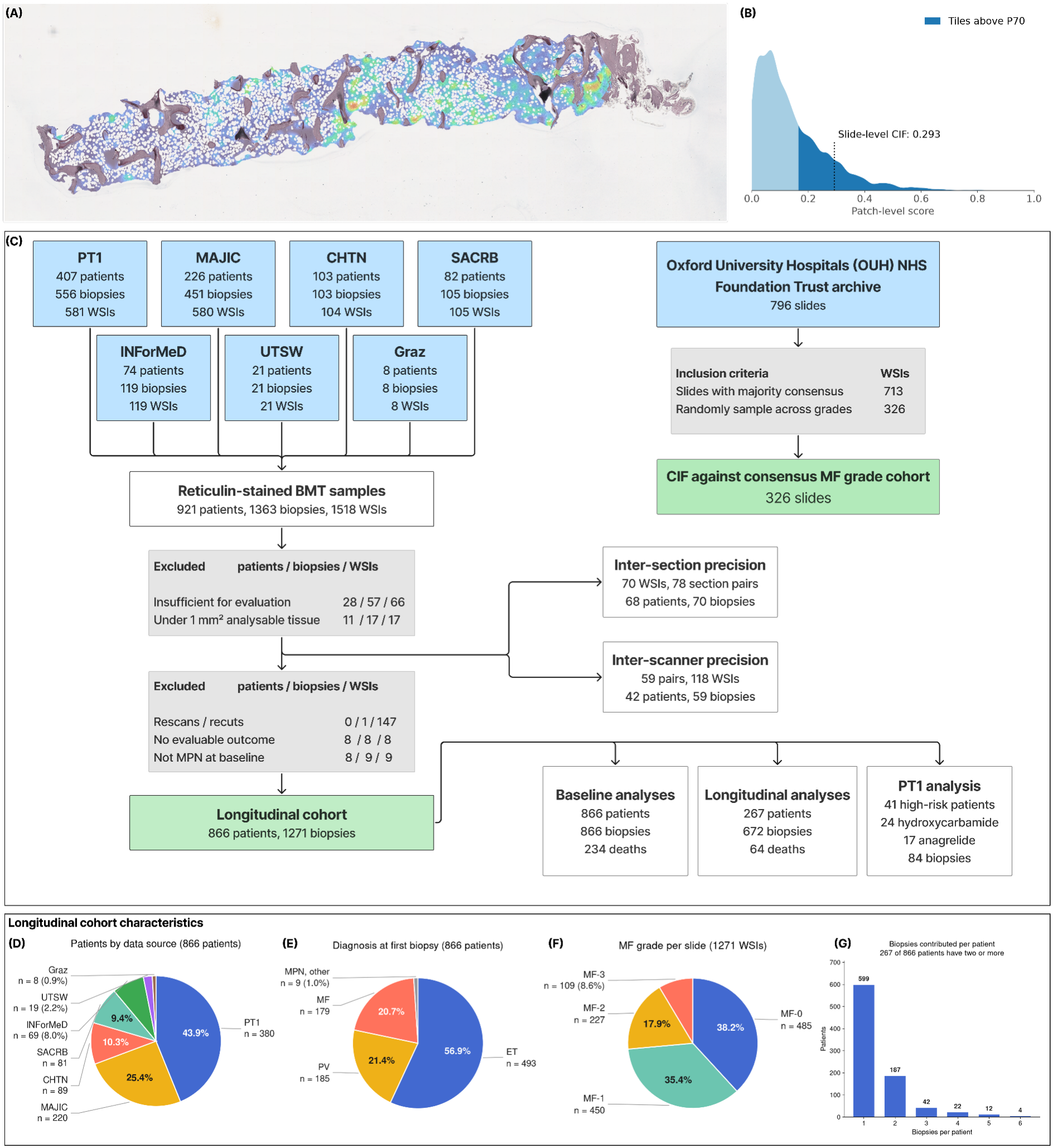
Continuous Indexing of Fibrosis (CIF) and study cohort. (A) Representative reticulin-stained bone marrow trephine with CIF heatmap overlay. Each analysable tile is assigned a fibrosis score from 0 (blue) to 1 (red); bone, fat, haemorrhage and artefact are excluded. (B) Distribution of tile-level CIF scores for the biopsy in (A). CIF Mean>P70, the metric used throughout, is the mean score of the highest-scoring 30% of analysable tiles (dark blue). (C) Study flow of 921 patients (1363 biopsies; 1518 WSI), 866 patients with 1271 biopsies comprised the longitudinal cohort; all contributed to baseline analyses (234 deaths), and 267 with two or more biopsies to longitudinal analyses (64 deaths). Reproducibility analyses used paired sections and scans from the same source archives, while CIF thresholds corresponding to conventional MF-grade boundaries were derived independently from the OUH cohort. (D) Data source, (E) MPN subtype at first evaluable biopsy, (F) pathologist-assigned MF grade, and (G) biopsies per patient in the longitudinal cohort. BMT, bone marrow trephine; WSI, whole-slide image(s); ET, essential thrombocythemia; PV, polycythemia vera; MF, myelofibrosis; PT1, Primary Thrombocythemia-1; MAJIC, UK randomised clinical trials comparing ruxolitinib with best available therapy in hydroxycarbamide-resistant or -intolerant ET and PV; CHTN, Cooperative Human Tissue Network; SACRB, South Australian Cancer Research Biobank; INForMeD, Investigating the Genetic and Cellular Basis of Sporadic and Familial Myeloid Disorders (Oxford); UTSW, UT Southwestern Medical Center; Graz, Medical University of Graz.

### Reproducibility of CIF across sections and scanners

Reproducibility of CIF was assessed on reticulin-stained BMT slides drawn from the same archive as the longitudinal cohort, using CIF version 2.1.2. Both analyses were restricted to slides with a linked clinical record, and applied the same tissue criteria as the longitudinal cohort (insufficient for evaluation, under 1 mm² of analysable tissue; Figure 1C). Inter-section variability was assessed on 70 WSIs from two centres (South Australian Cancer Research Biobank [SACRB], 38; Cooperative Human Tissue Network [CHTN], 32), each carrying two or more consecutive sections cut from the same trephine, with sections annotated by Ground Truth Labs team members, giving 144 sections and 78 within-image pairs (66 slides contributed two sections and 4 contributed three). One slide graded insufficient for evaluation was excluded. Inter-scanner variability was assessed on 59 MAJIC[^12–13^] slides, each scanned on both a PerkinElmer Vectra Polaris and a Hamamatsu NanoZoomer C13239-01, giving 118 WSIs. Two further pairs were excluded, one with less than 1 mm² of analysable tissue and one with an out-of-focus scan. The set comprised 22 MF-0, 30 MF-1, 4 MF-2 and 3 MF-3 slides. Agreement was summarised by Bland-Altman analysis, the one-way random-effects intraclass correlation coefficient [ICC(1,1)] and the repeatability coefficient (RC). Agreement in grade category at the ordinal regression thresholds was summarised by Cohen’s kappa (Supplementary Figure 6).

### Mapping conventional MF grade boundaries onto the CIF scale

To place the continuous CIF scale in the context of conventional MF grading, we mapped conventional MF grade boundaries onto the CIF scale using routine MPN diagnostic samples from the Oxford University Hospitals (OUH) NHS Foundation Trust archive. As part of our previous clinical evaluation study [^9^], 796 slides had been independently graded by 3–4 specialist haematopathologists. From these, 326 slides with a consensus reference MF grade, defined as at least 50% of pathologists assigning the same grade, were selected to provide a more balanced representation across MF grades because the archive was predominantly MF-0 and MF-1 (Figure 1C). A proportional odds ordinal regression was fitted using consensus reference MF grade as the outcome and CIF as the predictor. The resulting CIF thresholds corresponded to the MF-0/MF-1, MF-1/MF-2 and MF-2/MF-3 boundaries. These thresholds were used in subsequent analyses requiring discrete fibrosis boundaries.

### Longitudinal cohort and inclusion criteria

The longitudinal cohort, used for all prognostic and treatment analyses, included patients with MPN from seven international centres and clinical trial cohorts. This cohort was independent of the samples secured from the OUH archive for the previous clinical evaluation study. Analyses were based on 1363 reticulin-stained BMTs from 921 patients, represented by 1518 WSI, for which linked clinical data were available. Biopsies were excluded if the slide was insufficient for evaluation or provided less than 1 mm² of analysable tissue, and rescans or recuts of the same biopsy were collapsed to a single image. Patients were excluded if no evaluable outcome was recorded or if the diagnosis at baseline was not an MPN in chronic phase. The final cohort comprised 866 patients with 1271 biopsies (Figure 1C). Figure 1D, Figure 1E and Supplementary Table 1 describe the cohort at baseline. Figure 1G and Supplementary Table 2 describe the repeat-biopsy subset. Baseline was the earliest evaluable BMT for each patient and did not necessarily correspond to the diagnostic biopsy. Conventional WHO MF grade was assigned by at least one blinded expert haematopathologist, and the MF grade distribution of biopsies can be seen in Figure 1F. WSI were generated at the contributing centres or the University of Oxford. Over a median observation of 5.4 years (time from baseline biopsy to death or last follow-up) there were 234 deaths (27%). Of 267 patients with sequential biopsies, 64 (24%) died during follow-up. Sample collection and sharing complied with local ethical approvals, institutional review board (IRB) and/or research ethics committee (REC) requirements, and applicable consent procedures.

### Survival analyses

The endpoint for prognostic analyses was overall survival, defined as the time from baseline biopsy to death from any cause, with censoring at last follow-up. Associations between fibrosis measures and overall survival were assessed using Cox proportional hazards models. Hazard ratios for CIF are reported per 0.1-unit increase on its continuous 0–1 scale. Baseline CIF was evaluated in univariable models and in multivariable models adjusted for age, sex and conventional MF grade. Multivariable models were restricted to 759 patients with complete covariate data. Conventional MF grade was modelled as a categorical variable. Age and sex were included because they affect survival but are not themselves affected by marrow fibrosis, and were the most completely recorded clinical variables in the cohort. Conventional MF grade was included to determine whether CIF provided prognostic information beyond routine fibrosis assessment. Other clinical variables, including MPN subtype and blood counts, were not included in the primary models because they may be associated with both fibrosis severity and disease evolution, and adjustment could obscure part of the prognostic association of interest. Likelihood-ratio tests were used to assess the incremental prognostic information provided by CIF beyond conventional MF grade, and vice versa. Model fit was also compared using the Akaike information criterion (AIC), and discrimination was assessed using the concordance index (c-index) with 95% confidence intervals.

For longitudinal analyses, repeat fibrosis measurements were incorporated as time-varying covariates from the second biopsy onward. Models included the baseline fibrosis measure and change from baseline, defined at each repeat biopsy as the fibrosis measurement at that biopsy minus the baseline measurement. The change term was used to assess whether the repeat measurement provided prognostic information beyond baseline, rather than to assess an independent prognostic effect of fibrosis change.

### CIF analysis within stable conventionally assigned MF grades

To assess whether CIF captured prognostically relevant variation despite stable MF grade, analyses were restricted to patients in the longitudinal cohort whose conventionally assigned MF grade was unchanged across all available BMT biopsies. The prognostic information provided by repeat CIF measurement was assessed with and without adjustment for baseline MF grade.

### Survival analysis of transitions across fibrosis thresholds

We examined whether a reduction in CIF below a CIF-derived MF grade boundary was associated with subsequent survival. Among patients with CIF above the threshold at their first biopsy, those whose CIF fell below it at their second biopsy were compared with those whose CIF remained above it. The converse transition, from below to above each threshold, was similarly interrogated. Analyses were performed at thresholds corresponding to the MF-0/MF-1 and MF-1/MF-2 boundaries, which separate absent from detectable fibrosis and minimal from overt fibrosis, respectively. These boundaries represent the distinctions most relevant to MPN classification and response assessment [^1–5^]. Survival was measured from the date of the second biopsy so that follow-up began only after the fibrosis transition had been observed. Equivalent analyses based on conventionally assigned MF grade were performed at the same MF grade boundaries.

### Treatment-associated change in marrow fibrosis in the PT1 trial

PT1 contributed samples to the longitudinal cohort and provided an opportunity to evaluate CIF against an established treatment-associated fibrosis phenotype. Previous histological analysis demonstrated greater longitudinal reticulin accumulation with anagrelide than hydroxycarbamide in the high-risk randomised comparison [^10,11^]. We therefore examined whether CIF could quantitatively resolve this treatment-associated divergence in marrow fibrosis.

The PT1 cohort comprised 637 reticulin-stained biopsies from 466 participants across the trial programme. Of these, 128 biopsies were excluded because of missing clinical records, technical insufficiency, less than 1 mm² of analysable tissue, or the absence of an evaluable ET baseline because the earliest available biopsy followed transformation to MDS/AML. The treatment analysis was restricted to participants randomised to hydroxycarbamide or anagrelide within the high-risk PT1 comparison, excluding participants from other trial groups. Patients whose earliest eligible biopsy preceded trial entry by more than two years were also excluded to minimise attribution of pre-randomisation fibrosis evolution to subsequent treatment.

For the paired analysis, baseline was defined as the first eligible biopsy obtained no later than 30 days after trial entry and was paired with the last eligible biopsy obtained while the patient remained on the originally randomised treatment. This yielded 41 patients (24 hydroxycarbamide and 17 anagrelide), with median intervals between paired biopsies of 4.0 and 4.4 years, respectively. Within-patient changes in CIF and conventional MF grade were assessed using the Wilcoxon signed-rank test, and differences in change between treatment groups using the Mann–Whitney test. CIF was reported on the native 0-1 scale, with MF grade analysed in parallel using the same biopsy pairs and statistical tests.

Rates of fibrosis change were additionally assessed using linear mixed-effects models incorporating all eligible biopsies up to each patient’s last biopsy on the originally randomised treatment (84 biopsies from 41 patients), including 38 biopsies obtained before treatment initiation. Models included time from trial entry, treatment group and their interaction as fixed effects, with patient-specific random intercepts and slopes to account for repeated measurements. The time-by-treatment interaction tested whether the rate of fibrosis change differed between hydroxycarbamide and anagrelide.

## RESULTS

### Mapping conventional MF grade boundaries onto the CIF scale

The relationship between CIF and conventional MF grade was established in our clinical evaluation study of 713 routine diagnostic BMT samples from the OUH archive, with each sample independently assessed by 3–4 expert haematopathologists to derive a consensus reference MF grade. CIF correlated strongly with consensus grade (Spearman ρ = 0.73) and discriminated adjacent MF grades (area under the ROC curve 0.81–0.92) [^9^].

For the present study, we used 326 cases with a consensus reference MF grade, selected to provide a more balanced representation across grades, to derive CIF thresholds corresponding to conventional MF-grade boundaries (Supplementary Figure 1). Ordinal regression placed the MF-0/MF-1, MF-1/MF-2 and MF-2/MF-3 boundaries at CIF values of 0.188 (95% CI 0.171–0.205), 0.390 (95% CI 0.367–0.414) and 0.773 (95% CI 0.742–0.811), respectively. These thresholds were used in subsequent analyses requiring discrete fibrosis boundaries.

### Baseline CIF provides prognostic information beyond conventional MF grade

CIF was strongly associated with overall survival, with each 0.1-unit increase associated with a 27% increase in the hazard of death (HR 1.27, 95% CI 1.21–1.33, p < 0.001; c-index 0.694). Conventional MF grade was also prognostic (c-index 0.667), with progressively higher hazards for MF-1 (HR 1.43, 95% CI 1.04–1.99, p < 0.05), MF-2 (HR 3.09, 95% CI 2.15–4.44, p < 0.001) and MF-3 (HR 6.21, 95% CI 4.13–9.35, p < 0.001) relative to MF-0 (Table 1).

**Table 1.** Prognostic associations of baseline CIF and conventional MF grade with overall survival. Univariable and multivariable Cox proportional hazards models evaluating the association of CIF, conventional MF grade, age and sex with overall survival. Hazard ratios are reported per 0.1-unit increase in CIF per decade of age, with MF-0 and female sex as reference categories. Estimates are presented with 95% confidence intervals and p values; discrimination is reported using the concordance index (c-index).

| **Variable** | **Univariable** |  |  |  |  | **Multivariable** |  |  |  |  |
|  | **HR (95% CI)** | **p** | **C-index (95% CI)** | **N** | **Deaths** | **HR (95% CI)** | **p** | **C-index (95% CI)** | **N** | **Deaths** |
|---|---|---|---|---|---|---|---|---|---|---|
| CIF (per 0.1) | 1.27 (1.21-1.33) | <0.001 | 0.694 (0.656-0.730) | 866 | 234 | 1.18 (1.04-1.32) | <0.01 | 0.798 (0.766-0.834) | 759 | 191 |
| MF grade: MF-0 (Reference) | Reference |  | 0.667 (0.629-0.707) | 356 | 72 | Reference |  |  | 330 | 67 |
| MF grade: MF-1 | 1.43 (1.04-1.99) | <0.05 |  | 298 | 74 | 0.81 (0.52-1.28) | 0.374 |  | 279 | 67 |
| MF grade: MF-2 | 3.09 (2.15-4.44) | <0.001 |  | 139 | 51 | 0.87 (0.41-1.87) | 0.728 |  | 109 | 39 |
| MF grade: MF-3 | 6.21 (4.13-9.35) | <0.001 |  | 73 | 37 | 1.07 (0.39-2.94) | 0.888 |  | 41 | 18 |
| Age (per 10 years) | 2.29 (2.00-2.63) | <0.001 | 0.767 (0.733-0.800) | 759 | 191 | 2.24 (1.94-2.58) | <0.001 |  | 759 | 191 |
| Sex: Female (Reference) | Reference |  | 0.546 (0.505-0.582) | 390 | 86 | Reference |  |  | 390 | 86 |
| Sex: Male | 1.43 (1.07-1.90) | <0.05 |  | 369 | 105 | 1.46 (1.09-1.95) | <0.05 |  | 369 | 105 |

After adjustment for age and sex, both CIF and conventional MF grade remained prognostic when evaluated in separate models (Supplementary Table 3). CIF had an adjusted HR of 1.17 per 0.1-unit increase (95% CI 1.11–1.24, p < 0.001), with similar discrimination for models containing CIF or MF grade (c-index 0.797 versus 0.791, respectively). We next assessed whether CIF provided prognostic information beyond conventional MF grade by including both fibrosis measures with age and sex in the same model. CIF remained associated with survival (HR 1.18 per 0.1-unit increase, 95% CI 1.04–1.32, p < 0.01; Figure 2A, Table 1), while addition of MF grade produced little further change in discrimination (c-index 0.798).

**Figure 2.**
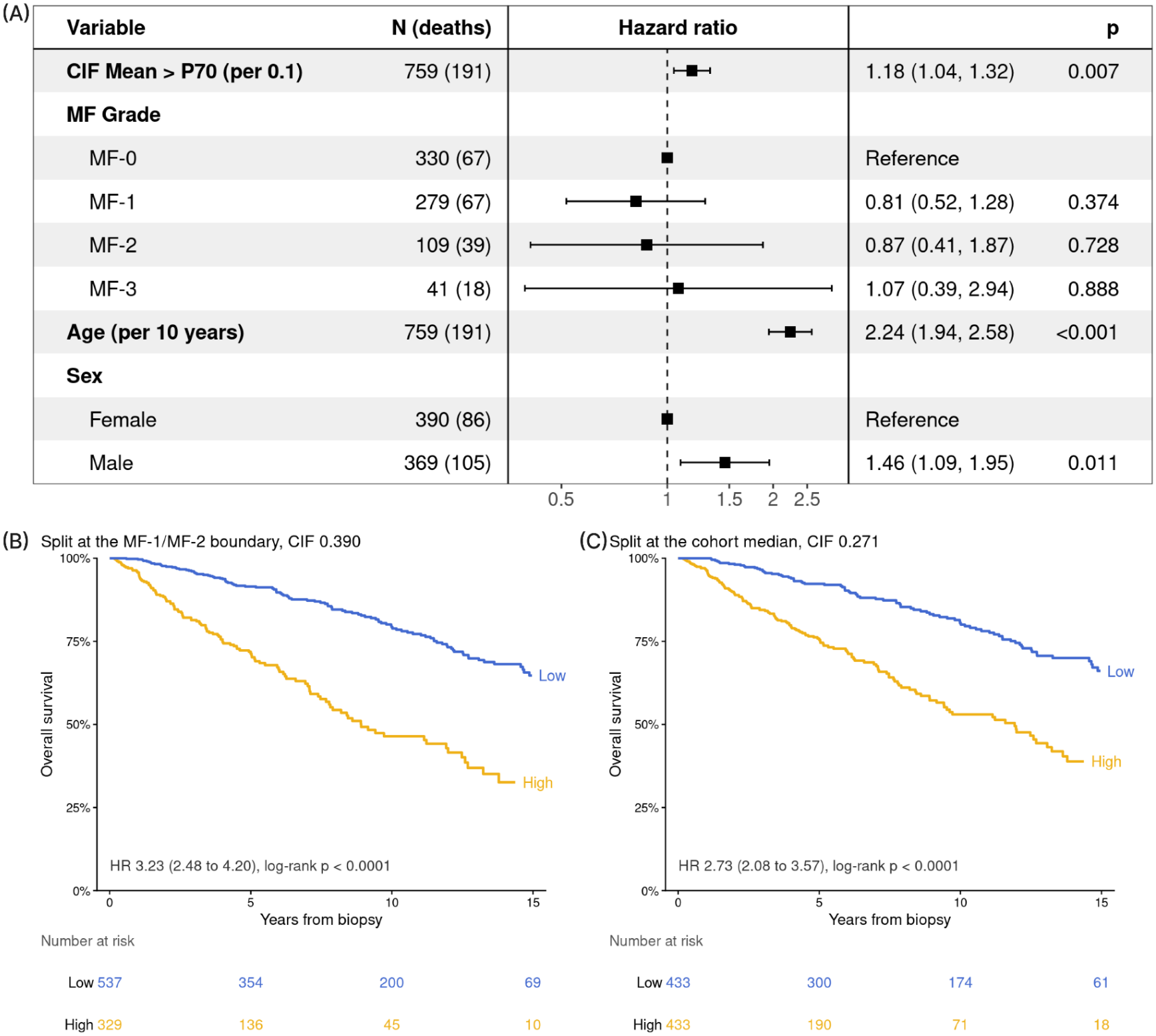
Baseline CIF provides prognostic information beyond conventional MF grade. (A) Multivariable Cox proportional hazards model of baseline CIF, conventional MF grade, age and sex in 759 patients with complete data (191 deaths). Hazard ratios are shown per 0.1-unit increase in CIF, per decade of age, and relative to MF-0 and female sex; squares indicate point estimates and horizontal lines 95% confidence intervals. (B, C) Kaplan–Meier estimates of overall survival from baseline biopsy in 866 patients with MPN, stratified by CIF above or below (B) the MF-1/MF-2-equivalent threshold (0.390) and (C) the cohort median (0.271). Hazard ratios with 95% confidence intervals and log-rank p values are shown, with numbers at risk below each panel.

Likelihood-ratio testing further supported the incremental prognostic information provided by CIF. Adding CIF to a model containing MF grade significantly improved model fit (p < 0.001), whereas adding MF grade to a model containing CIF did not (p = 0.486; Table 2). Continuous CIF also provided the best-fitting baseline fibrosis model by AIC, outperforming conventional four-level MF grade by 18.0 AIC units (Supplementary Figure 2).

**Table 2.** Incremental prognostic information provided by CIF and conventional MF grade. Nested Cox proportional hazards models were compared using likelihood-ratio tests to assess the additional prognostic information provided by CIF beyond conventional MF grade, and by MF grade beyond CIF. CIF was evaluated as either a continuous measure or four categories defined by analytically derived MF-grade boundaries (“binned”). Degrees of freedom indicate the number of additional model parameters tested. LR, likelihood ratio; df, degrees of freedom.

| **Base model** | **+ Added term** | **df** | **LR χ<sup>2</sup>** | **p** |
|---|---|---|---|---|
| MF grade | + CIF (binned) | 3 | 14.5 | <0.01 |
| CIF<br>(binned) | + MF grade | 3 | 6.2 | 0.100 |
| MF grade | + CIF (continuous) | 1 | 16.5 | <0.001 |
| CIF (continuous) | + MF grade | 3 | 2.4 | 0.486 |

Importantly, the additional prognostic information provided by CIF was not solely attributable to its continuous scale. Categorising CIF into four groups using the analytically derived MF-related boundaries retained substantial prognostic discrimination (c-index 0.677 versus 0.694 for continuous CIF) and remained more discriminatory than conventional MF grade (c-index 0.667; Supplementary Tables 4 and 5). However, continuous CIF remained the best-fitting model, indicating that clinically relevant information is lost when the quantitative fibrosis phenotype is categorised. Prognostic stratification by baseline CIF was also robust to alternative threshold selection (Figure 2B-C; Supplementary Figure 3).

### Longitudinal CIF measurement provides prognostic information beyond baseline fibrosis assessment

Among 267 patients with repeat biopsies, 64 deaths occurred during follow-up. The latest available CIF measurement was strongly associated with overall survival and showed greater discrimination than baseline CIF alone (HR 1.26 per 0.1-unit increase, 95% CI 1.15–1.39, p < 0.001; c-index 0.690 versus 0.669). MF grade at the latest biopsy was also prognostic (HR 1.71, 95% CI 1.33–2.21, p < 0.001), but showed lower discrimination (c-index 0.636) (Figure 3; Table 3).

**Figure 3.**
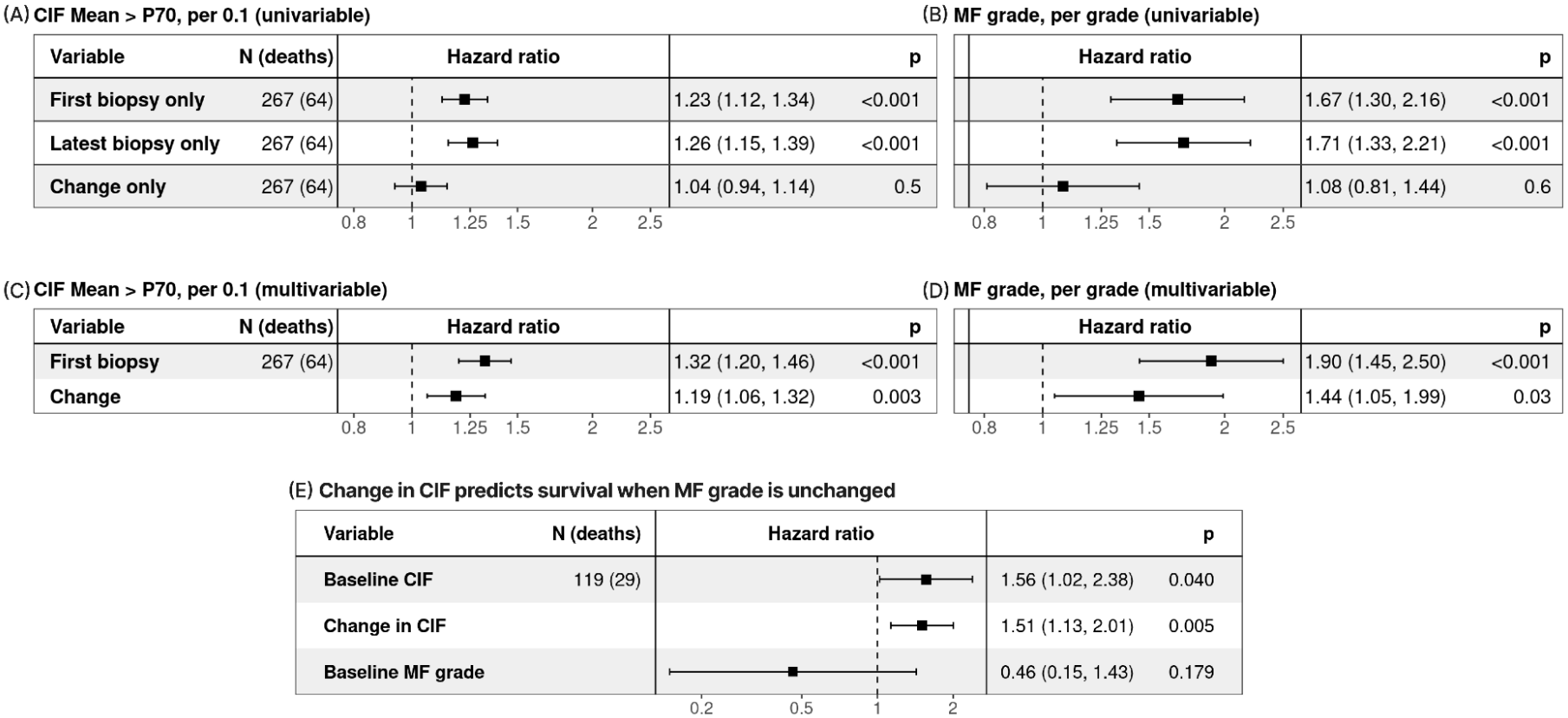
Repeat fibrosis assessment provides prognostic information beyond baseline measurement, including when MF grade is unchanged. Cox proportional hazards models for overall survival in 267 patients with two or more biopsies (64 deaths), using (A, C) CIF Mean>P70 and (B, D) MF grade. (A, B) Univariable models of fibrosis at the first biopsy, fibrosis at the latest biopsy and change from the first biopsy. (C, D) Multivariable models containing first biopsy fibrosis and change, with repeat measurements entered as time-varying covariates from the second biopsy onward. (E) Multivariable model in the 119 patients whose MF grade was unchanged across all biopsies (29 deaths), containing baseline CIF, change in CIF and baseline MF grade. Hazard ratios are per 0.1-unit increase in CIF and per MF grade, shown with 95% confidence intervals on a log scale. Because the units differ, CIF and MF grade hazard ratios are not directly comparable.

**Table 3.**
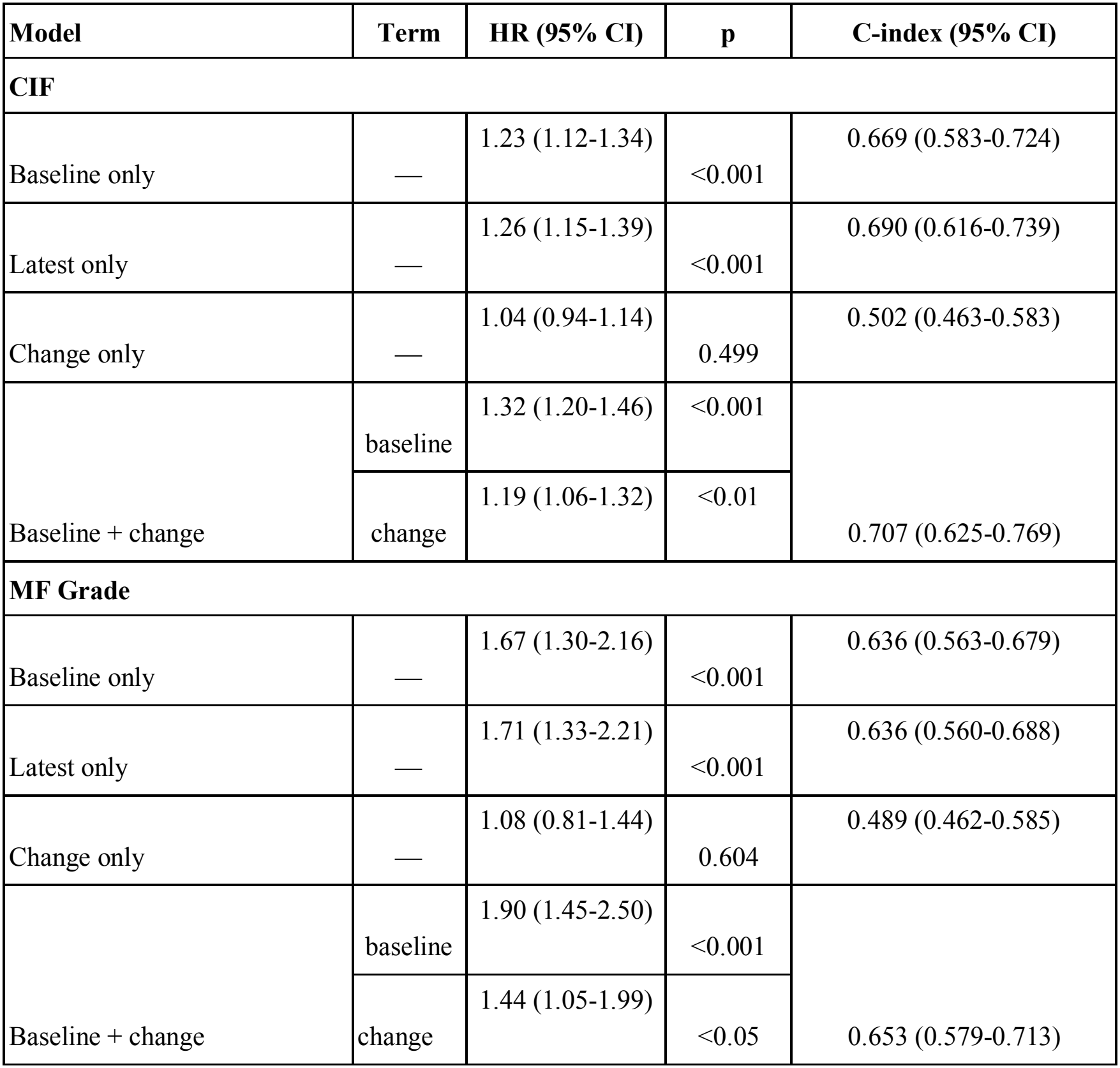
Prognostic value of longitudinal fibrosis assessment. Cox proportional hazards models in 267 patients with repeat biopsies (64 deaths) evaluating baseline fibrosis, latest fibrosis, change from baseline, and baseline fibrosis together with change from baseline. Repeat measurements were incorporated as time-varying covariates from the second biopsy onward. Hazard ratios for CIF are reported per 0.1-unit increase and are presented with 95% confidence intervals and p values; model discrimination is reported using the concordance index (c-index). In models containing baseline fibrosis and change from baseline, the change term assesses the additional prognostic information provided by repeat measurement beyond baseline assessment.

We next assessed whether repeat CIF measurement provided prognostic information beyond the baseline assessment. In a time-varying Cox model parameterised using baseline CIF and change from baseline, both terms were associated with overall survival (baseline CIF: HR 1.32 per 0.1-unit increase, 95% CI 1.20–1.46, p < 0.001; change: HR 1.19 per 0.1-unit increase, 95% CI 1.06–1.32, p < 0.01), with a combined c-index of 0.707. In contrast, change from baseline considered alone was not prognostic (HR 1.04, 95% CI 0.94–1.14, p = 0.499; c-index 0.502). Since baseline, change and latest CIF are algebraically related, baseline-plus-change and baseline-plus-latest models contain equivalent information. The association of the change term in the combined model therefore indicates that repeat CIF assessment adds prognostic information beyond the baseline measurement, rather than demonstrating that the fibrosis change is prognostic independently of the baseline fibrosis level.

### Longitudinal CIF remains prognostically informative despite stable conventional MF grade

Having established that repeat CIF assessment provided prognostic information beyond the baseline measurement, we next asked whether this additional information persisted in patients whose conventional MF grade remained stable. Among 119 patients whose MF grade was unchanged across all available biopsies, 29 died during follow-up. Longitudinal CIF remained associated with overall survival in a model containing baseline CIF (HR 1.35, 95% CI 1.06– 1.71; p < 0.05) and after additional adjustment for baseline MF grade (HR 1.51, 95% CI 1.13– 2.01; p < 0.01) (Figure 3E, Supplementary Table 6). Thus, longitudinal CIF identified prognostically relevant fibrosis evolution within patients classified as stable by conventional MF grading.

### CIF-defined fibrosis transitions stratify subsequent survival

We next examined whether the additional resolution of CIF could identify clinically interpretable fibrosis transitions associated with subsequent outcome. Among patients with fibrosis above the MF-0/MF-1 or MF-1/MF-2 boundary at baseline, we compared subsequent survival according to whether fibrosis had fallen below or remained above the corresponding boundary at the second biopsy. Survival was measured from the second biopsy.

At the MF-0/MF-1 boundary (CIF 0.188), 34 of 181 patients crossed below the CIF threshold and had better subsequent survival than the 147 who remained above (6 versus 43 deaths; HR 0.35, 95% CI 0.15–0.82; log-rank p = 0.012). In contrast, the corresponding reduction in conventional MF grade, observed in 29 of 157 patients, did not significantly distinguish survival (HR 0.54; p = 0.15). Similarly, at the MF-1/MF-2 boundary (CIF 0.390), 22 of 101 patients crossed below the CIF threshold and had better subsequent survival (4 versus 28 deaths; HR 0.30; 95% CI 0.11-0.88; p = 0.020), whereas the corresponding MF-grade transition, observed in 8 of 54 patients, did not distinguish outcome (3 versus 19 deaths; HR 0.53; p = 0.305) (Figure 4).

**Figure 4.**
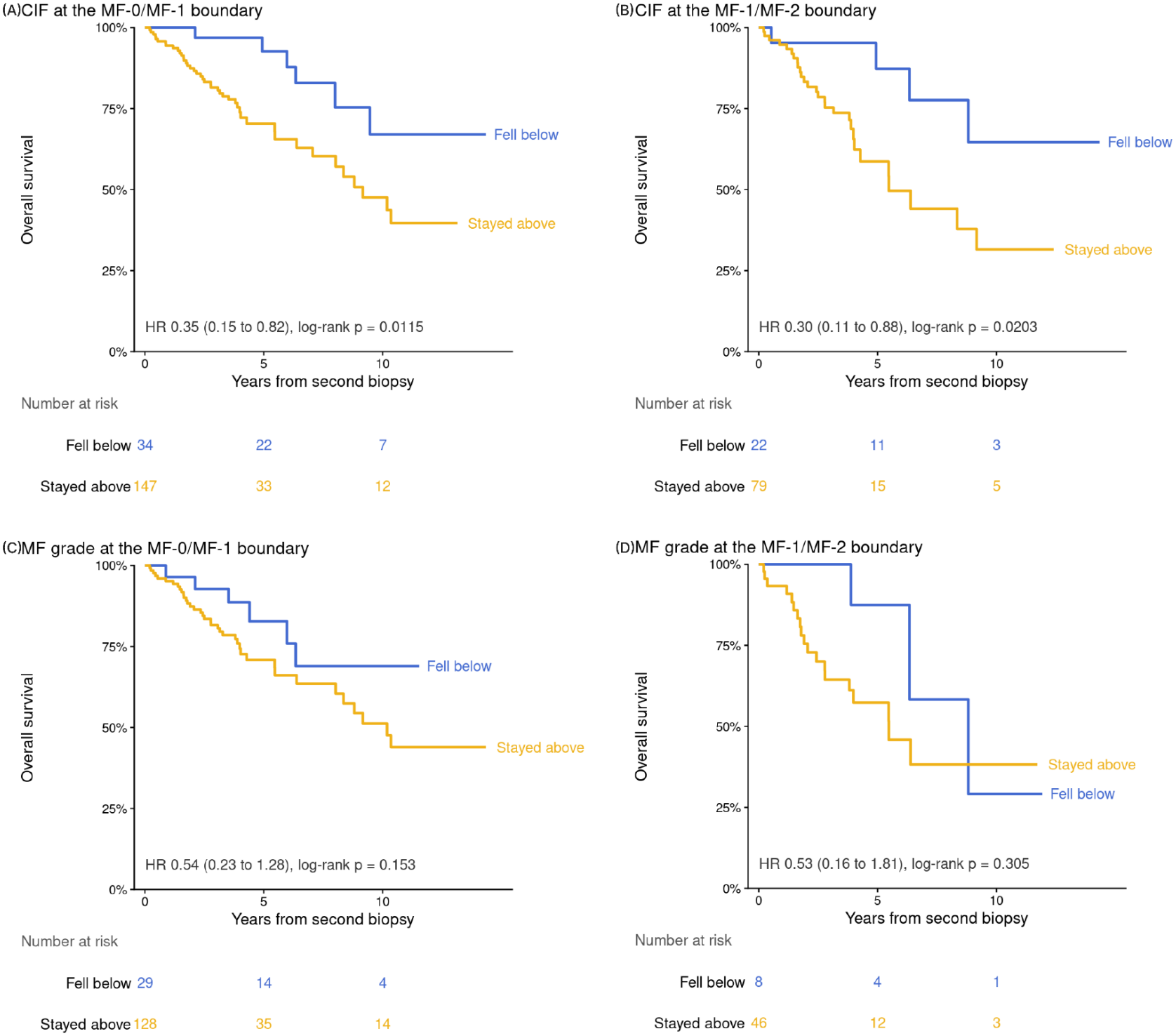
Reduction in fibrosis across grade-equivalent thresholds identifies better subsequent survival by CIF but not conventional MF grade. Kaplan–Meier estimates of overall survival from the second biopsy among patients with fibrosis above the relevant boundary at the first biopsy, stratified by whether fibrosis fell below or remained above that boundary at the second biopsy. (A, B) CIF at thresholds corresponding to the (A) MF-0/MF-1 boundary (0.188) and (B) MF-1/MF-2 boundary (0.390). (C, D) Corresponding transitions assessed by conventional MF grade at the (C) MF-0/MF-1 and (D) MF-1/MF-2 boundaries. Hazard ratios with 95% confidence intervals and log-rank p values are shown, with numbers at risk below each panel.

We also examined transitions in the opposite direction. Crossing above the MF-0/MF-1 boundary was not significantly associated with survival by either measure. However, at the MF-1/MF-2 boundary, an increase above the CIF threshold was associated with worse subsequent survival (HR 2.18, 95% CI 1.08–4.39; p = 0.026), whereas the corresponding increase in conventional MF grade was not (HR 1.50; p = 0.26) (Supplementary Figure 4).

Taken together, these analyses show that quantitative transitions across MF-related CIF thresholds can identify differences in subsequent survival that are not distinguished by corresponding changes in conventional MF grade. However, relatively few patients crossed these thresholds and the number of events was small; these analyses should therefore be considered exploratory and prognostic and do not establish that reducing fibrosis improves survival.

### CIF quantitatively resolves treatment-associated fibrosis evolution in PT1

We next assessed whether CIF could resolve treatment-associated fibrosis evolution in the high-risk PT1 randomised comparison of hydroxycarbamide versus anagrelide. Previous histological analysis of PT1 demonstrated greater longitudinal reticulin accumulation with anagrelide [^11^], providing an established treatment-associated fibrosis phenotype against which to evaluate quantitative assessment.

Baseline fibrosis was similar between treatment arms by both CIF (median 0.158 with hydroxycarbamide versus 0.121 with anagrelide; p = 0.865) and conventional MF grade (p = 0.621). Fibrosis increased during anagrelide treatment by CIF (median change 0.164; p < 0.01) and MF grade (8 of 17 patients increased by at least one grade and 1 decreased; p < 0.05), whereas neither measure changed significantly with hydroxycarbamide (CIF median change −0.033, p = 0.303; MF grade p = 0.790) (Supplementary Figure 5). The increase from baseline was greater with anagrelide than hydroxycarbamide by both CIF (median change −0.033 with hydroxycarbamide versus 0.164 with anagrelide; p = 0.001) and MF grade (p = 0.016), and fibrosis at the last on-treatment biopsy was higher in the anagrelide arm by both measures (CIF median 0.136 with hydroxycarbamide versus 0.385 with anagrelide, p < 0.001; MF grade p < 0.001) (Figure 5).

**Figure 5.**
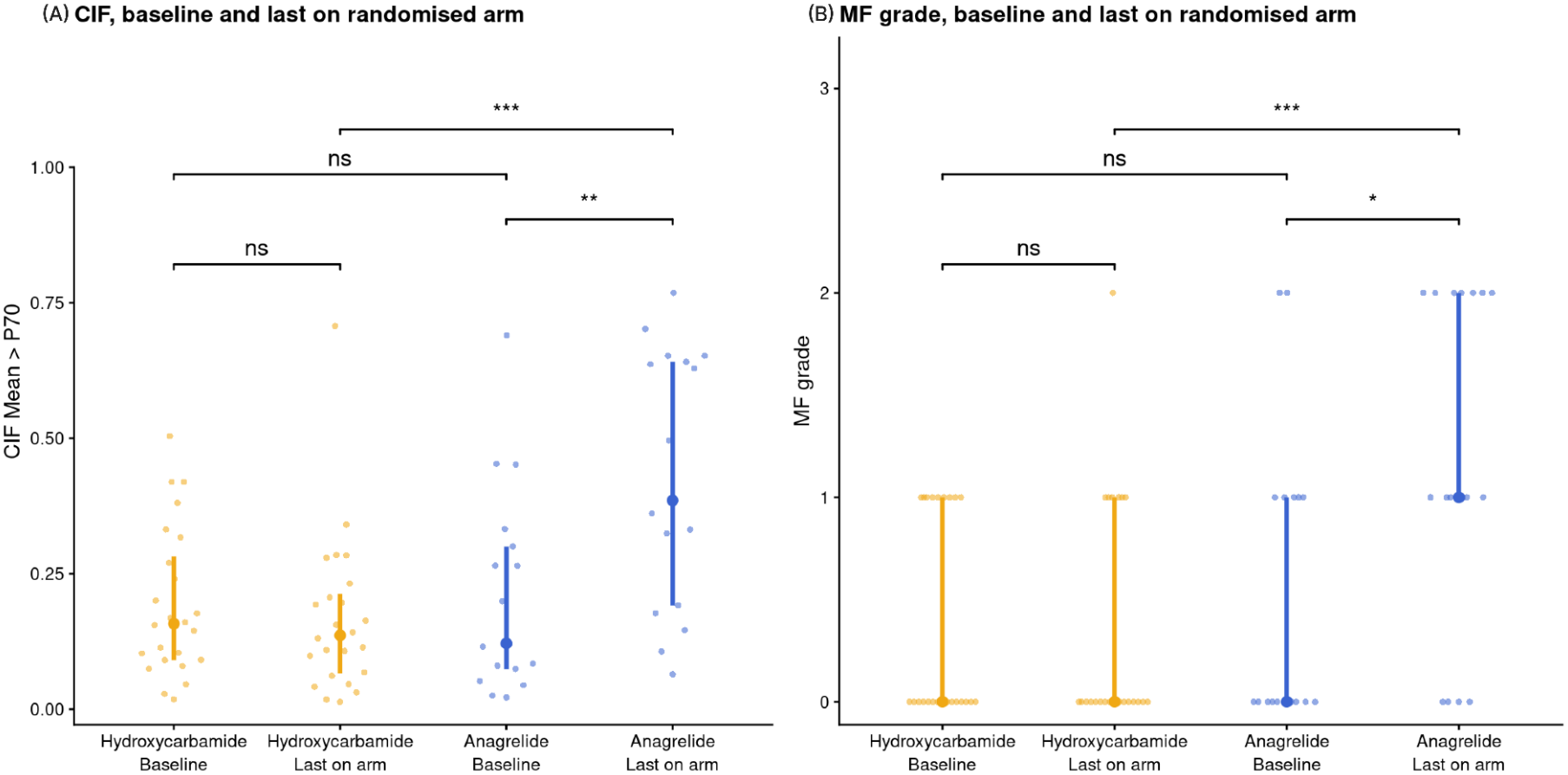
CIF quantitatively resolves treatment-associated fibrosis evolution in PT1. Marrow fibrosis in high-risk patients randomised to hydroxycarbamide (n = 24) or anagrelide (n = 17) in the PT1 trial (see Methods), assessed by (A) CIF and (B) pathologist-assigned MF grade. Each panel shows the baseline biopsy and the last biopsy obtained on the randomised treatment before crossover. Points are individual patients, and the large marker and bar show the group median and interquartile range. Within-arm changes were tested by Wilcoxon signed-rank test and between-arm differences by Mann-Whitney test. Baseline fibrosis did not differ between arms (CIF p = 0.865; MF grade p = 0.621). Fibrosis increased within the anagrelide arm but not the hydroxycarbamide arm, and was higher with anagrelide at the last on-treatment biopsy by both measures (CIF p < 0.001; MF grade p < 0.001). ns, not significant; *p < 0.05; **p < 0.01; ***p < 0.001.

Longitudinal modelling of all 84 eligible biopsies from the 41 randomised patients further demonstrated divergent fibrosis trajectories between treatment arms. CIF increased by an estimated 0.036 units per year with anagrelide compared with −0.002 units per year with hydroxycarbamide (on the 0-1 CIF scale, treatment-by-time interaction p < 0.01). Conventional MF grade showed a concordant effect, increasing by 0.101 grades per year with anagrelide compared with −0.003 grades per year with hydroxycarbamide (interaction p < 0.05) (Supplementary Table 7). Thus, CIF quantitatively reproduced the established treatment-associated divergence in marrow fibrosis within the randomised PT1 comparison, demonstrating its ability to resolve longitudinal treatment-associated change on a continuous scale.

Longitudinal modelling of all 84 eligible biopsies from the 41 randomised patients further demonstrated divergent fibrosis trajectories between treatment arms. CIF increased by an estimated 0.036 units per year with anagrelide compared with −0.002 units per year with hydroxycarbamide (on the 0-1 CIF scale, treatment-by-time interaction p < 0.01). Conventional MF grade showed a concordant effect, increasing by 0.101 grades per year with anagrelide compared with −0.003 grades per year with hydroxycarbamide (interaction p < 0.05) (Supplementary Table 7). Thus, CIF quantitatively reproduced the established treatment-associated divergence in marrow fibrosis within the randomised PT1 comparison, demonstrating its ability to resolve longitudinal treatment-associated change on a continuous scale.

## DISCUSSION

We demonstrate that bone marrow fibrosis in MPN is a continuous, clinically informative phenotype with prognostic and longitudinal variation that is incompletely captured by conventional MF grading. Building on our previous development and clinical validation of Continuous Indexing of Fibrosis (CIF) [^7–9^], we show that the additional resolution afforded by quantitative assessment is clinically meaningful. Baseline CIF was strongly associated with overall survival and retained prognostic information beyond conventional MF grade, while repeat assessment added information beyond baseline measurement. Most importantly, longitudinal CIF remained prognostically informative even when conventional MF grade was unchanged across all available biopsies. Quantitative fibrosis assessment therefore resolves clinically relevant disease evolution within states classified as stable by conventional pathology.

This within-grade signal is central to the value of continuous fibrosis measurement. Patients classified as having stable MF grade nevertheless showed quantitative fibrosis evolution associated with subsequent survival. This finding cannot be explained simply by the placement of conventional MF-grade boundaries: categorising CIF using analytically derived MF-related thresholds retained substantial prognostic information but remained less informative than continuous CIF. The information gained from CIF therefore reflects measurement of fibrosis as a continuous phenotype, rather than merely an alternative means of assigning categorical grades. Conventional grading necessarily compresses a heterogeneous biological phenotype into four states, concealing variation within those states that our data show is prognostically relevant. These quantitative trajectories may reflect spatial remodelling of the marrow microenvironment before sufficient change has accumulated to cross an MF-grade boundary [^14^]. Integration with spatial molecular profiling may help define the cellular and molecular programmes underlying these quantitative fibrosis phenotypes [^15,16^]. The threshold analyses provide a clinically interpretable demonstration of this additional resolution. Reductions in CIF across MF-related quantitative thresholds identified patients with better subsequent survival, whereas corresponding MF-grade transitions did not distinguish outcome. At the MF-1/MF-2 boundary, movement in the opposite direction was also informative: progression above the CIF threshold was associated with worse subsequent survival, whereas the corresponding increase in conventional MF grade was not. Together, these findings show that clinically relevant fibrosis evolution can occur both within and across conventional grade boundaries and can be resolved more precisely by quantitative assessment. Although the number of threshold transitions and events was limited, the consistency of these findings with the within-grade and longitudinal analyses supports the clinical relevance of fibrosis as a continuously evolving phenotype.

These findings have direct implications for the evaluation of disease-modifying therapies in MPN [^17,18^]. Fibrosis is incorporated into MPN response assessment [^3–5^], but categorical grading can register change only when sufficient fibrosis evolution occurs to cross a grade boundary. Continuous assessment instead quantifies the magnitude, direction and rate of fibrosis evolution, including changes occurring within conventional grades. This distinction is particularly relevant to therapeutic trials seeking evidence that an intervention modifies the underlying disease state rather than simply controlling peripheral blood counts or symptoms. PT1 provides proof of principle in randomised clinical-trial material. CIF quantitatively reproduced the established divergence in fibrosis between anagrelide and hydroxycarbamide and resolved significantly different longitudinal trajectories between treatment arms on a continuous scale, concordant with conventional MF grading. Notably, this was demonstrated in ET, where marrow fibrosis is typically absent or limited to low grades and categorical assessment therefore provides relatively little dynamic range [^11^][^19^]. The combination of prognostic relevance and sensitivity to treatment-associated marrow change provides a strong rationale for prospective incorporation of quantitative fibrosis into MPN therapeutic trials alongside molecular, haematological and clinical endpoints.

Several considerations will be important in extending these findings. The observational analyses were retrospective, and patients undergoing repeat biopsy represent a selected population. The threshold analyses included relatively few transitions and events, while the PT1 analysis was necessarily restricted to participants with suitable longitudinal biopsy material. Nevertheless, the convergence of prognostic, longitudinal and randomised treatment-associated evidence across these analyses supports the robustness of the central finding: quantitative fibrosis captures clinically relevant information beyond categorical grading. Prospective studies incorporating serial CIF alongside molecular, haematological and clinical outcomes can now determine how quantitative marrow response relates to other dimensions of disease modification and define its role as a therapeutic biomarker.

In conclusion, bone marrow fibrosis is a continuous and evolving manifestation of MPN biology, and clinically relevant disease evolution occurs within states considered stable by conventional grading. CIF resolves this prognostically relevant variation, adds information beyond baseline and conventional MF-grade assessment, and quantitatively captures an established treatment-associated fibrosis phenotype in randomised PT1 material. By linking continuous measurement of marrow disease evolution with prognosis and treatment-associated change, CIF provides a framework for quantitative assessment of disease modification in MPN therapeutic trials.

## Acknowledgements

The authors thank Diana Iarossi and Melanie Pudney of the South Australian Cancer Research Biobank for data collection. We also thank all the patients who consented to the use of their samples and data in this research.

## Data availability

The study analysed de-identified clinical and whole-slide image data from multiple institutional cohorts and clinical trials. PT1 and MAJIC data were provided by the Universities of Cambridge and Birmingham, respectively, under data transfer agreements with the University of Oxford. Additional datasets were obtained under separate institutional agreements with the University of Oxford and Ground Truth Labs Ltd. Permission for onward distribution has not been established. Individual-level clinical data and whole-slide images are not currently available for redistribution by the authors; access would require approval from the relevant data custodians. Aggregate results are provided in the manuscript and supplementary materials.

