## Supplemental Material for "Quantitative assessment of bone marrow fibrosis reveals prognostic disease evolution in myeloproliferative neoplasms"

**SUPPLEMENTARY RESULTS**

**Supplementary Table 1. Baseline characteristics of the longitudinal cohort, by data source.** Characteristics of the 866 patients with MPN are presented by contributing clinical trial or tissue archive and overall. Baseline was defined as the earliest evaluable biopsy for each patient. Values are n (%) or median (IQR), unless otherwise indicated. PT1, Primary Thrombocythemia-1; MAJIC, UK randomised trials comparing ruxolitinib with best available therapy in hydroxycarbamide-resistant or -intolerant essential thrombocythemia and polycythemia vera; CHTN, Cooperative Human Tissue Network; SACRB, South Australian Cancer Research Biobank; INForMeD, Investigating the Genetic and Cellular Basis of Sporadic and Familial Myeloid Disorders (Oxford); UTSW, UT Southwestern Medical Center; Graz, Medical University of Graz; MF, myelofibrosis; ET, essential thrombocythemia; PV, polycythemia vera; WSI, whole-slide image(s).

| **Characteristic** |  | **PT1** | **MAJIC** | **CHTN** | **SACRB** | **INForMeD** | **UTSW** | **Graz** | **All** |
| --- | --- | --- | --- | --- | --- | --- | --- | --- | --- |
| **Cohort** | Patients | 380 | 220 | 89 | 81 | 69 | 19 | 8 | 866 |
|  | WSI | 509 | 436 | 89 | 102 | 108 | 19 | 8 | 1271 |
|  | WSI per patient, median (max) | 1 (4) | 2 (6) | 1 (1) | 1 (3) | 1 (6) | 1 (1) | 1 (1) | 1 (6) |
| **Demographics** | Age at baseline, median (IQR) | 56 (44-68) | 66 (55-71) | 63 (58-73) | 72 (64-78) | 68 (57-72) | 69 (65-73) | 57 (51-60) | 63 (50-71) |
|  | Female | 189 (50%) | 108 (49%) | 52 (58%) | 13 (16%) | 19 (28%) | 7 (37%) | 2 (25%) | 390 (45%) |
|  | Male | 150 (39%) | 111 (50%) | 33 (37%) | 34 (42%) | 23 (33%) | 12 (63%) | 6 (75%) | 369 (43%) |
|  | Age or sex missing | 41 (11%) | 1 (0%) | 4 (4%) | 34 (42%) | 27 (39%) | - | - | 107 (12%) |
| **Diagnosis at baseline** | ET | 370 (97%) | 73 (33%) | 29 (33%) | 6 (7%) | 15 (22%) | - | - | 493 (57%) |
|  | PV | 1 (0%) | 146 (66%) | 26 (29%) | 1 (1%) | 7 (10%) | - | 4 (50%) | 185 (21%) |
|  | MF, primary or secondary | 9 (2%) | 1 (0%) | 26 (29%) | 73 (90%) | 47 (68%) | 19 (100%) | 4 (50%) | 179 (21%) |
|  | MPN, other | - | - | 8 (9%) | 1 (1%) | - | - | - | 9 (1%) |
| **MF grade at baseline** | MF-0 | 210 (55%) | 88 (40%) | 38 (43%) | 1 (1%) | 15 (22%) | - | 4 (50%) | 356 (41%) |
|  | MF-1 | 134 (35%) | 99 (45%) | 25 (28%) | 16 (20%) | 10 (14%) | 12 (63%) | 2 (25%) | 298 (34%) |
|  | MF-2 | 35 (9%) | 28 (13%) | 20 (22%) | 24 (30%) | 23 (33%) | 7 (37%) | 2 (25%) | 139 (16%) |
|  | MF-3 | 1 (0%) | 5 (2%) | 6 (7%) | 40 (49%) | 21 (30%) | - | - | 73 (8%) |
| **Outcome** | Deaths | 119 (31%) | 34 (15%) | 9 (10%) | 49 (60%) | 16 (23%) | 7 (37%) | - | 234 (27%) |
|  | Time to death or last follow-up, median years (IQR) | 11.9 (7.5-14.5) | 4.8 (2.5-5.0) | 5.8 (3.8-7.8) | 3.8 (2.1-6.8) | 3.4 (1.8-5.0) | 3.7 (2.3-5.0) | 0.8 (0.6-1.0) | 5.4 (3.5-11.2) |

**Supplementary Table 2. Characteristics of the repeat-biopsy cohort, by data source. Characteristics of the 267 patients with two or more evaluable biopsies (672 WSI) are shown by contributing cohort and overall**. The table summarises baseline diagnosis, conventional MF grade across all biopsies, interval between first and last biopsy, change in MF grade from first to last biopsy, and subsequent AML or MDS. Values are n (%) or median (IQR), as indicated; percentages are calculated within the relevant patient or WSI group. AML, acute myeloid leukaemia; MDS, myelodysplastic syndrome; WSI, whole-slide image**.**

| **Characteristic** |  | **PT1** | **MAJIC** | **CHTN** | **SACRB** | **INForMeD** | **UTSW** | **Graz** | **All** |
| --- | --- | --- | --- | --- | --- | --- | --- | --- | --- |
| **Cohort** | Patients | 110 (29%) | 119 (54%) | - | 19 (23%) | 19 (28%) | - | - | 267 (31%) |
|  | WSI | 239 | 335 | - | 40 | 58 | - | - | 672 |
|  | WSI per patient, median (max) | 2 (4) | 2 (6) | - | 2 (3) | 2 (6) | - | - | 2 (6) |
| **Diagnosis at baseline** | ET | 109 (99%) | 31 (26%) | - | 2 (11%) | - | - | - | 142 (53%) |
|  | PV | - | 88 (74%) | - | - | 3 (16%) | - | - | 91 (34%) |
|  | MF, primary or secondary | 1 (1%) | - | - | 17 (89%) | 16 (84%) | - | - | 34 (13%) |
|  | MPN, other | - | - | - | - | - | - | - | - |
| **MF grade at biopsy (WSIs)** | MF-0 | 130 (54%) | 106 (32%) | - | - | 4 (7%) | - | - | 240 (36%) |
|  | MF-1 | 76 (32%) | 160 (48%) | - | 5 (12%) | 14 (24%) | - | - | 255 (38%) |
|  | MF-2 | 29 (12%) | 63 (19%) | - | 11 (28%) | 16 (28%) | - | - | 119 (18%) |
|  | MF-3 | 4 (2%) | 6 (2%) | - | 24 (60%) | 24 (41%) | - | - | 58 (9%) |
| **Follow-up** | Interval between first and last biopsy, years, median (IQR) | 5.0 (3.3-8.2) | 1.5 (1.1-3.8) | - | 1.6 (0.9-5.0) | 1.1 (0.6-2.0) | - | - | 3.1 (1.1-5.0) |
|  | Patients with MF grade change from first to last biopsy | 49 (45%) | 62 (52%) | - | 6 (32%) | 9 (47%) | - | - | 126 (47%) |
|  | MF grade increased | 31 (28%) | 45 (38%) | - | 4 (21%) | 3 (16%) | - | - | 83 (31%) |
|  | MF grade decreased | 18 (16%) | 17 (14%) | - | 2 (11%) | 6 (32%) | - | - | 43 (16%) |
|  | Patients with AML or MDS at later biopsy | 2 (2%) | 1 (1%) | - | - | 5 (26%) | - | - | 8 (3%) |

**Supplementary Table 3. Prognostic associations of CIF and conventional MF grade with overall survival after adjustment for age and sex**. Two separate Cox proportional hazards models were fitted, one containing baseline CIF, age and sex and the other containing baseline conventional MF grade, age and sex. Analyses were restricted to 759 patients with complete data for all model terms (191 deaths); 107 of 866 patients were excluded because age or sex was unavailable. Hazard ratios for CIF are reported per 0.1-unit increase and for age per decade, with MF-0 and female sex as reference categories.

|  | **Variable** | **HR (95% CI)** | **p** | **C-index (95% CI)** | **N** | **Deaths** |
| --- | --- | --- | --- | --- | --- | --- |
| **CIF** | CIF (per 0.1) | 1.17 (1.11-1.24) | <0.001 | 0.797 (0.764-0.832) | 759 | 191 |
|  | Age (per 10 years) | 2.23 (1.94-2.56) | <0.001 |  | 759 | 191 |
|  | Sex: Female (Reference) | Reference | |  | 390 | 86 |
|  | Sex: Male | 1.45 (1.08-1.93) | <0.05 |  | 369 | 105 |
| **MF grade** | MF grade: MF-0 (Reference) | Reference | | 0.791 (0.759-0.825) | 330 | 67 |
|  | MF grade: MF-1 | 1.21 (0.86-1.70) | 0.284 |  | 279 | 67 |
|  | MF grade: MF-2 | 2.06 (1.37-3.10) | <0.001 |  | 109 | 39 |
|  | MF grade: MF-3 | 3.43 (2.00-5.89) | <0.001 |  | 41 | 18 |
|  | Age (per 10 years) | 2.28 (1.98-2.62) | <0.001 |  | 759 | 191 |
|  | Sex: Female (Reference) | Reference | |  | 390 | 86 |
|  | Sex: Male | 1.49 (1.12-1.99) | <0.01 |  | 369 | 105 |

**Supplementary Table 4. Prognostic associations of CIF categorised using quantitative MF-related boundaries.** Univariable Cox proportional hazards model of overall survival in 866 patients (234 deaths), with baseline CIF categorised into four groups using the derived MF-related thresholds of 0.188 (MF-0/MF-1), 0.390 (MF-1/MF-2) and 0.773 (MF-2/MF-3). The lowest category (CIF-0) was the reference group.

| **Variable** | **HR (95% CI)** | **p** | **C-index (95% CI)** | **N** | **Deaths** |
| --- | --- | --- | --- | --- | --- |
| CIF (binned): CIF-0 (Reference) | Reference | | 0.677 (0.641-0.716) | 297 | 63 |
| CIF (binned): CIF-1 | 1.21 (0.83-1.77) | 0.329 |  | 240 | 46 |
| CIF (binned): CIF-2 | 2.88 (2.05-4.03) | <0.001 |  | 235 | 79 |
| CIF (binned): CIF-3 | 5.63 (3.81-8.32) | <0.001 |  | 94 | 46 |

**Supplementary Table 5. Prognostic models incorporating CIF and conventional MF grade.** Two Cox proportional hazards models of overall survival were fitted in 866 patients (234 deaths), each containing baseline CIF and conventional MF grade simultaneously, without additional covariates. CIF was modelled continuously (hazard ratio per 0.1-unit increase) in the first model and categorised into four groups using the derived MF-related thresholds of 0.188, 0.390 and 0.773 in the second. The lowest CIF category (CIF-0) and MF-0 were the respective reference groups.

| **Analysis**  **Type** | **Variable** | **HR (95% CI)** | **p** | **C-index**  **(95% CI)** | **N** | **Deaths** |
| --- | --- | --- | --- | --- | --- | --- |
| **Continuous CIF + MF grade** | CIF (per 0.1) | 1.26 (1.13-1.40) | <0.001 | 0.698 (0.665-0.735) | 866 | 234 |
|  | MF grade: MF-0 (Reference) | Reference | |  | 356 | 72 |
|  | MF grade: MF-1 | 0.88 (0.59-1.33) | 0.555 |  | 298 | 74 |
|  | MF grade: MF-2 | 0.90 (0.45-1.83) | 0.778 |  | 139 | 51 |
|  | MF grade: MF-3 | 1.21 (0.50-2.93) | 0.673 |  | 73 | 37 |
| **Categorised CIF + MF grade** | CIF(binned): CIF-0 (Reference) | Reference | | 0.686 (0.657-0.728) | 297 | 63 |
|  | CIF(binned): CIF-1 | 1.28 (0.80-2.04) | 0.301 |  | 240 | 46 |
|  | CIF(binned): CIF-2 | 2.76 (1.55-4.91) | <0.001 |  | 235 | 79 |
|  | CIF(binned): CIF-3 | 3.31 (1.51-7.27) | <0.01 |  | 94 | 46 |
|  | MF grade: MF-0 (Reference) | Reference | |  | 356 | 72 |
|  | MF grade: MF-1 | 0.91 (0.57-1.46) | 0.690 |  | 298 | 74 |
|  | MF grade: MF-2 | 1.15 (0.61-2.16) | 0.670 |  | 139 | 51 |
|  | MF grade: MF-3 | 2.09 (0.94-4.67) | 0.071 |  | 73 | 37 |

**Supplementary Table 6.** **Prognostic information from longitudinal CIF within stable conventional MF grades.** Analysis was restricted to 119 patients whose conventional MF grade remained unchanged across all available biopsies (29 deaths). Time-varying Cox models included baseline CIF and change from baseline, with or without adjustment for baseline conventional MF grade. Hazard ratios for CIF are reported per 0.1-unit increase. The change term assesses whether repeat CIF measurement provides prognostic information beyond baseline CIF and should not be interpreted as an effect of fibrosis change independent of the latest CIF measurement. Baseline MF grade was modelled as an ordinal variable (per one-grade increase).

| **Model** | **Variable** | **HR (95% CI)** | **p** | **C-index (95% CI)** | **N** | **Deaths** |
| --- | --- | --- | --- | --- | --- | --- |
| **CIF** | Baseline CIF | 1.18 (1.03-1.36) | <0.05 | 0.659 (0.540-0.772) | 119 | 29 |
|  | Change in CIF | 1.35 (1.06-1.71) | <0.05 |  | 119 | 29 |
| **CIF + Baseline MF grade** | Baseline CIF | 1.56 (1.02-2.38) | <0.05 | 0.688 (0.577-0.797) | 119 | 29 |
|  | Change in CIF | 1.51 (1.13-2.01) | <0.01 |  | 119 | 29 |
|  | Baseline MF grade  (per grade) | 0.46 (0.15-1.43) | 0.179 |  | 119 | 29 |

**Supplementary Table 7. Treatment-associated rates of fibrosis change in PT1.** Linear mixed-effects models of longitudinal CIF and conventional MF grade in 41 patients from the high-risk PT1 randomised comparison of hydroxycarbamide (n = 24) versus anagrelide (n = 17). Models incorporated all eligible biopsies up to each patient’s last biopsy on randomised treatment and included time from trial entry, treatment arm and their interaction as fixed effects, with patient-specific random intercepts and slopes. Estimated slopes are reported in units per year, on the native 0-1 scale for CIF and in grades for MF grade. The treatment-by-time interaction tests whether the rate of fibrosis change differs between treatment arms. HU, hydroxycarbamide; Anag., anagrelide; LME, linear mixed-effects model.

| **Metric** | **Patients** | **HU** | **Anag.** | **LME slope HU per year** | **LME slope Anag. per year** | **Interaction p** |
| --- | --- | --- | --- | --- | --- | --- |
| **CIF** | 41 | 24 | 17 | -0.0022 | 0.0358 | <0.01 |
| **MF grade**  **(per grade)** | 41 | 24 | 17 | -0.0026 | 0.1006 | <0.05 |

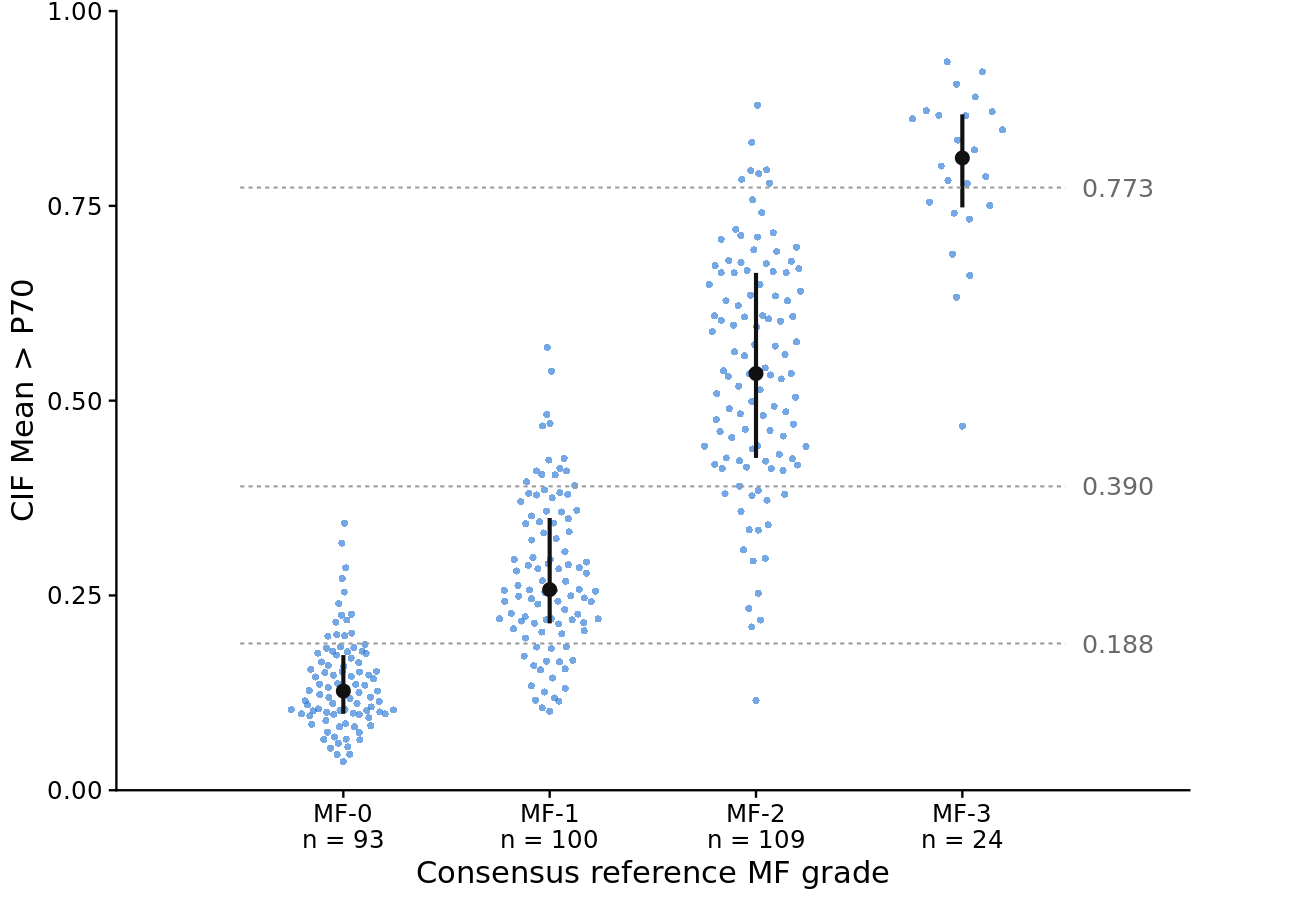

**Supplementary Figure 1. Mapping conventional MF grade onto the continuous CIF scale.** Distribution of CIF in 326 BMT samples with a consensus reference MF grade assigned by 3–4 expert haematopathologists. Points represent individual samples; large markers and bars indicate group means and 95% CIs. Horizontal dashed lines indicate the CIF thresholds corresponding to the MF-0/MF-1 (0.188), MF-1/MF-2 (0.390) and MF-2/MF-3 (0.773) boundaries, derived by proportional-odds ordinal regression. The 326 cases were selected from the clinical evaluation cohort to provide a more balanced representation across conventional MF grades.

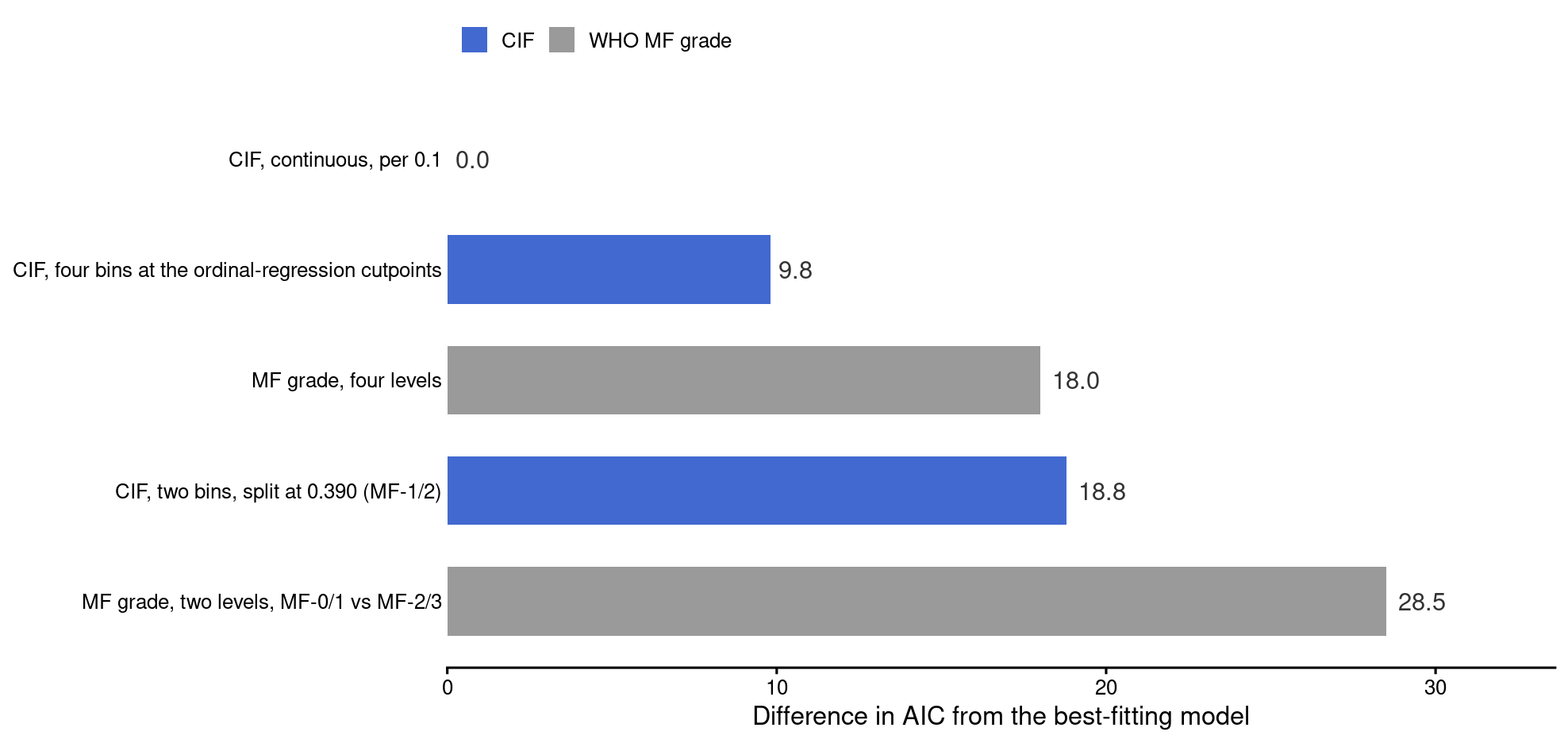

**Supplementary Figure 2. Continuous CIF provides the best-fitting baseline fibrosis model for overall survival.** Cox proportional hazards models fitted to the baseline (first available) biopsy of each patient (n = 866, 234 deaths), each containing a single fibrosis marker. Bars show the difference in Akaike information criterion (delta-AIC) relative to the best-fitting model, so that 0 denotes the best fit and larger values indicate worse fit. CIF is modelled continuously, discretised into four bins at the CIF-to-grade boundaries of 0.188, 0.390 and 0.773, or dichotomised at the grade-1/2 boundary; WHO MF grade is modelled as four levels or dichotomised as MF-0/1 versus MF-2/3. CIF-derived models are shown in blue and WHO grade models in gray. Continuous CIF fitted best, outperforming the four-level WHO grade by 18.0 units; discretising CIF cost 9.8 units and dichotomising it 18.8, while dichotomising the WHO grade was worst at 28.5 units.

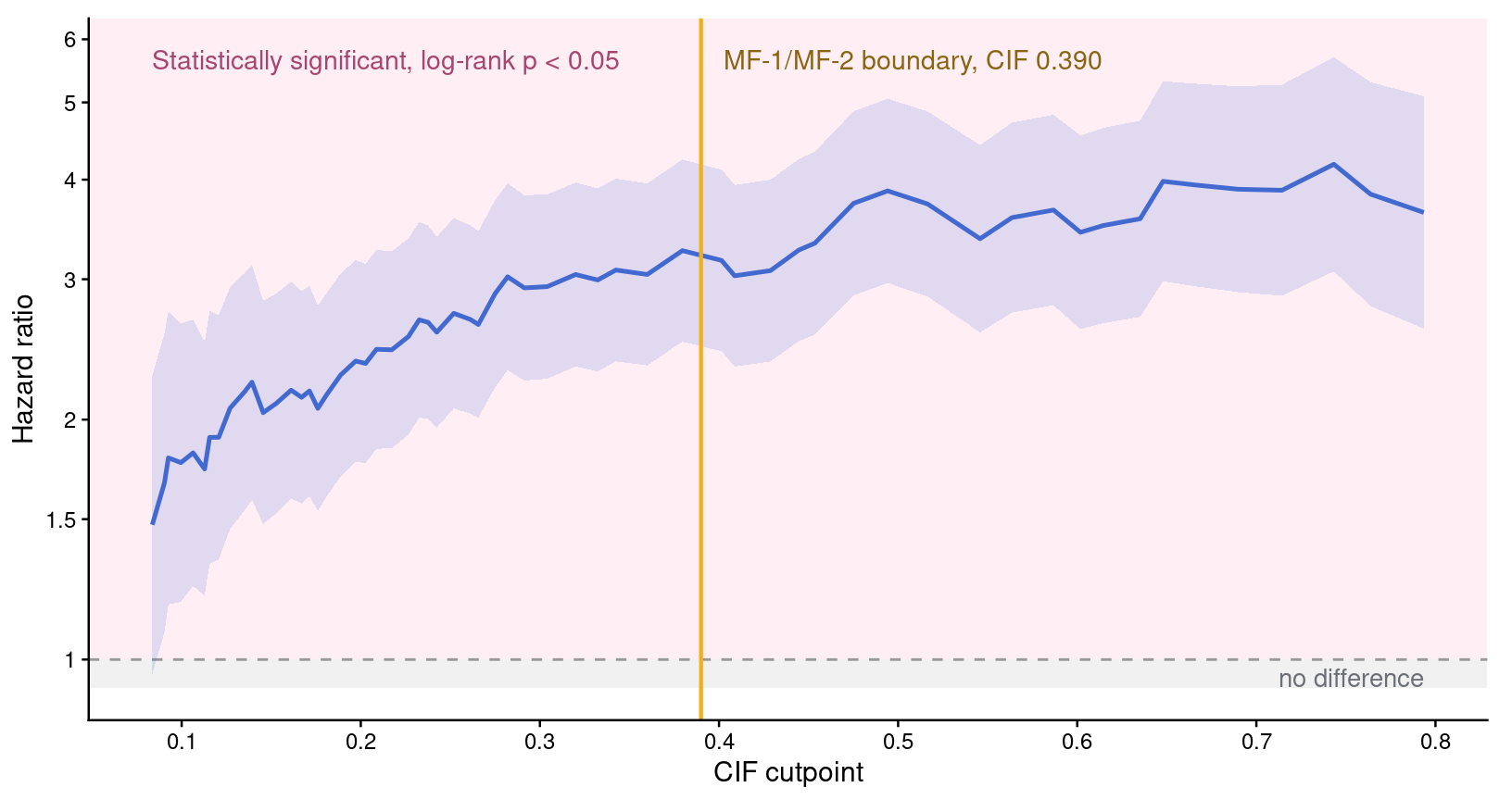

**Supplementary Figure 3. Prognostic stratification by baseline CIF is robust to threshold selection.** Hazard ratios for higher versus lower baseline CIF across a range of baseline CIF cut-points in 866 patients with MPN. The solid line shows the hazard ratio and the shaded band the 95% CI; the horizontal dashed line indicates no difference in hazard (HR 1.0). The vertical line indicates the derived MF-1/MF-2-equivalent CIF threshold (0.390). Prognostic separation was observed across a broad range of CIF cut-points.

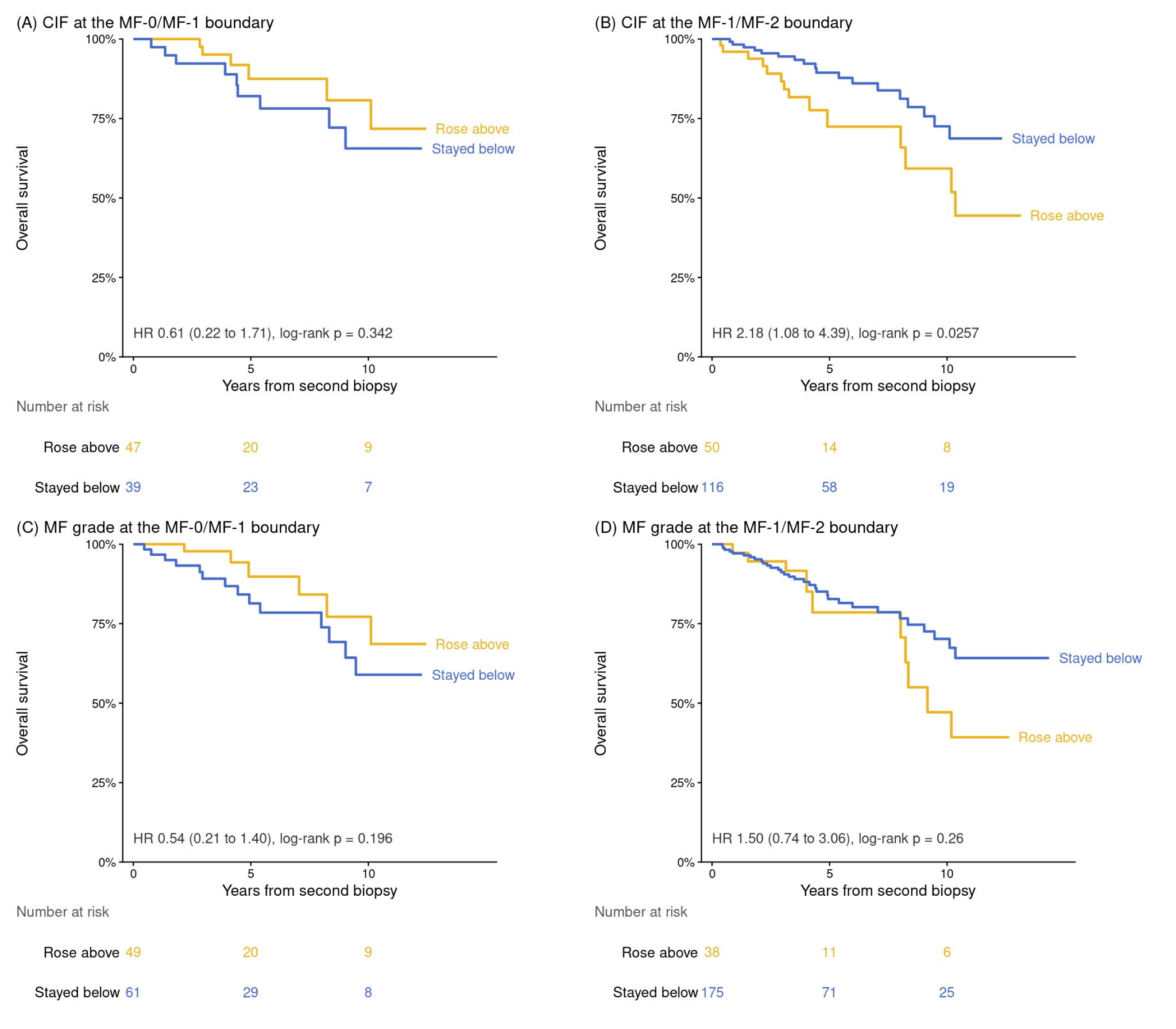

**Supplementary Figure 4. Upward transitions across quantitative fibrosis thresholds and subsequent survival**. Kaplan–Meier estimates of overall survival from the second biopsy among patients with fibrosis below the relevant boundary at the first biopsy, stratified by whether fibrosis rose above or remained below that boundary at the second biopsy. (A, B) CIF at thresholds corresponding to the (A) MF-0/MF-1 boundary (0.188; 47 of 86 patients crossed above) and (B) MF-1/MF-2 boundary (0.390; 50 of 166 crossed above). (C, D) Corresponding transitions assessed by conventional MF grade at the (C) MF-0/MF-1 boundary (49 of 110 patients increased) and (D) MF-1/MF-2 boundary (38 of 213 increased). Hazard ratios with 95% CIs and log-rank p values are shown, with numbers at risk below each panel**.**

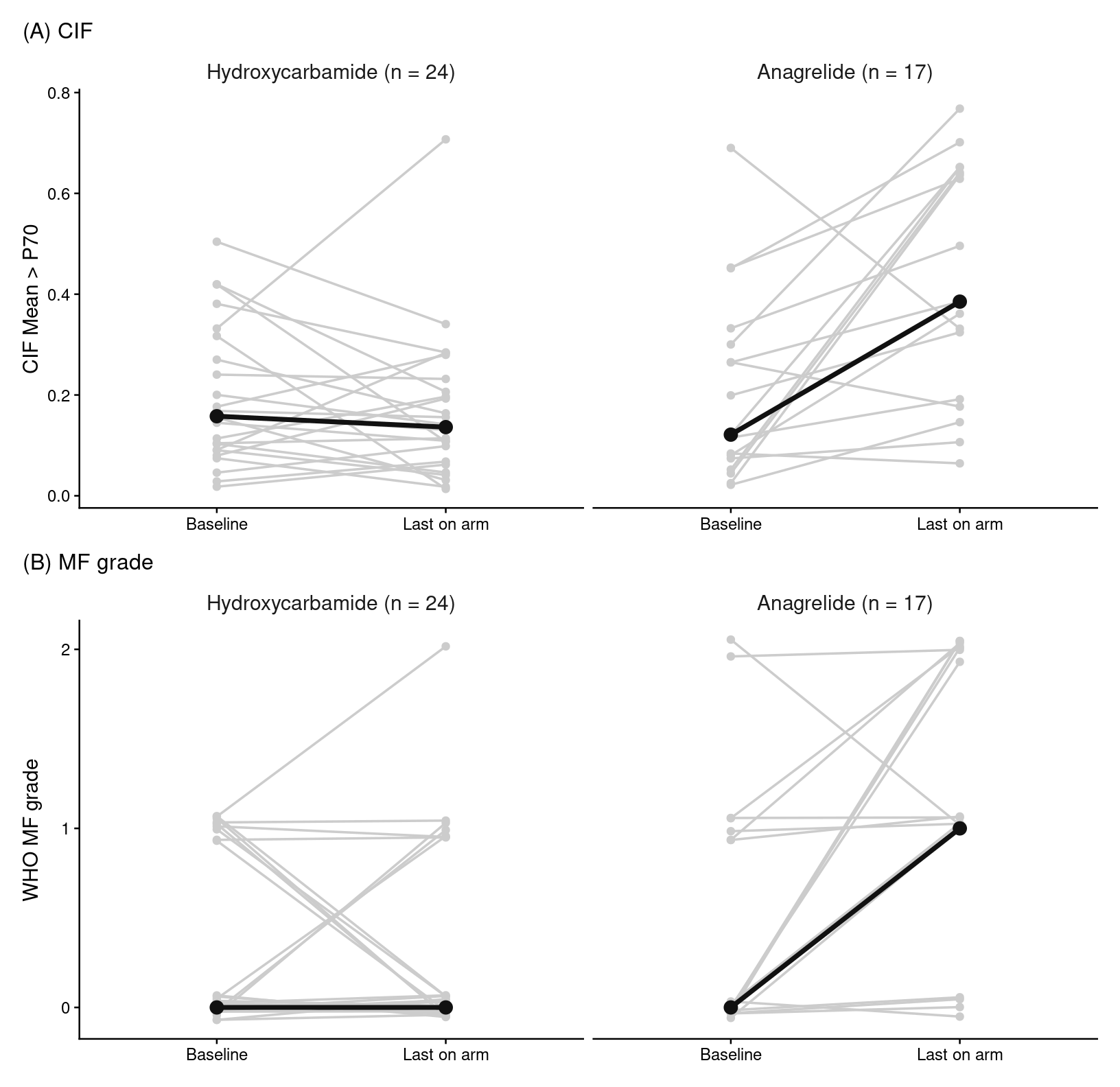

**Supplementary Figure 5. Within-patient fibrosis change according to treatment allocation in PT1**. Paired baseline and last on-treatment fibrosis measurements in patients from the high-risk PT1 randomised comparison of hydroxycarbamide (n = 24) versus anagrelide (n = 17), assessed by (A) CIF and (B) conventional MF grade. Grey lines connect measurements from individual patients; black lines and markers indicate group medians at baseline and the last on-treatment biopsy.

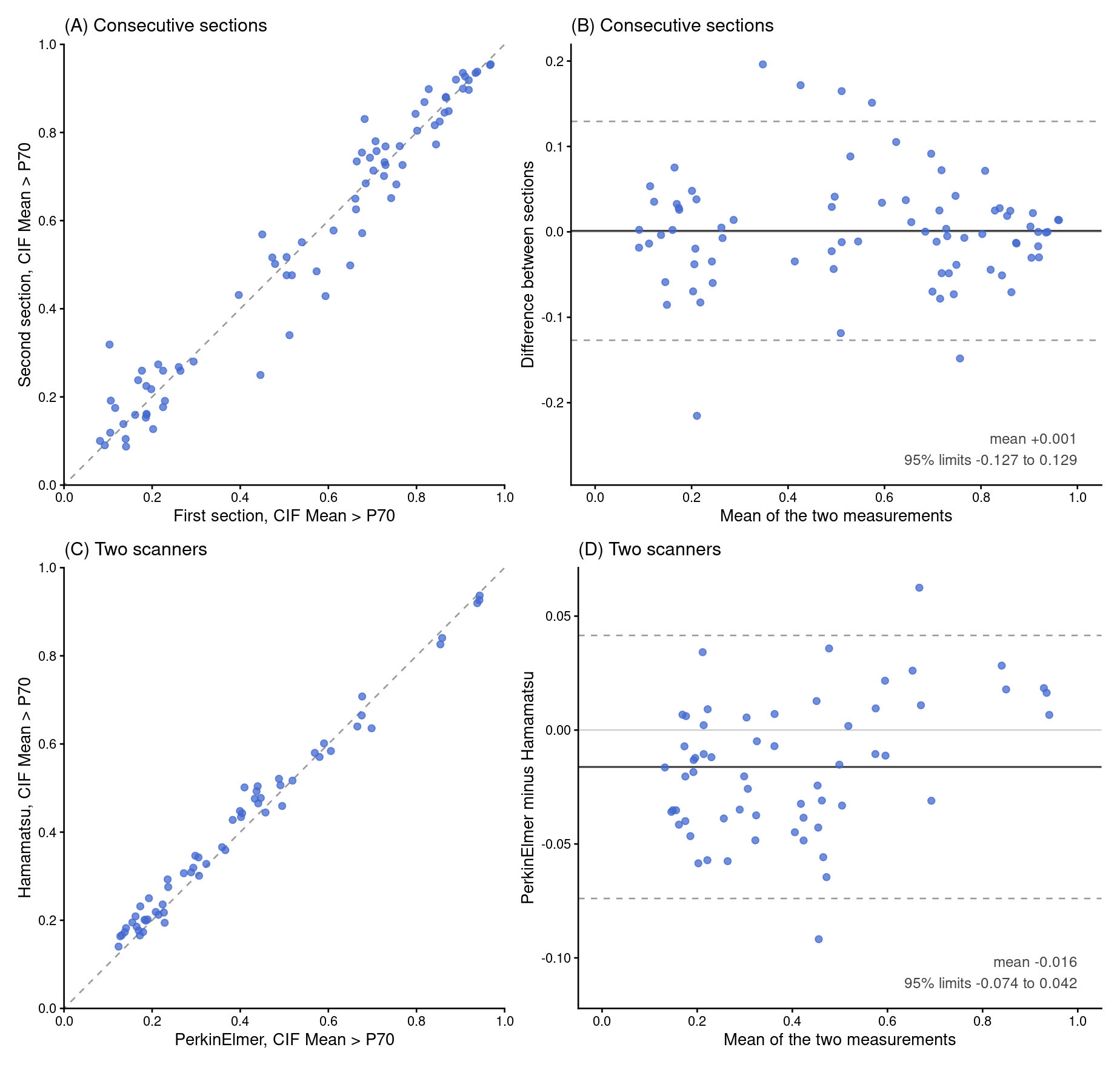

**Supplementary Figure 6.** **Reproducibility of CIF across consecutive sections and scanners.** Agreement in CIF measurements across (A, B) consecutive sections from the same trephine (78 pairs from 70 WSI) and (C, D) the same slide digitised on two scanners (59 pairs). (A, C) Paired CIF measurements shown against the line of perfect agreement. (B, D) Corresponding Bland-Altman plots. Inter-section agreement was ICC(1,1) 0.975 with a repeatability coefficient of 0.129; inter-scanner agreement was ICC(1,1) 0.988 with a repeatability coefficient of 0.066. Hamamatsu scans yielded systematically higher CIF values than PerkinElmer scans (Wilcoxon signed-rank p = 0.00011). When measurements were categorised using the CIF-derived MF-related thresholds, consecutive sections were assigned to the same category in 84.6% of pairs (Cohen's kappa = 0.785; quadratic-weighted kappa = 0.931) and paired scans in 89.8% (kappa = 0.854; quadratic-weighted kappa = 0.935). All disagreements involved adjacent categories; in all six inter-scanner disagreements, the Hamamatsu scan was assigned to the higher category.
